# Implementation of automated CAR T-cell manufacturing within an ongoing Phase 2 trial of CD19 CAR T: a split-source comparability study

**DOI:** 10.64898/2026.12.12.26370016

**Authors:** Sarah Danis, Tal Ogen, Danielle Keizer, Fatima Awwad, Moria Levy, Shiri Meron-Sudai, Irina Tachlytski, Mazal Siman-Tov, Amilia Meir, Sivan Yakobi, Orit Itzhaki, Abraham Avigdor, Ronit Marcus, Elad Jacoby, Dror Harats, Kathleen Zohorsky, Ido Nevo, Tamara Laskowski, Jonathan H. Esensten

**Affiliations:** Advanced Biotherapy Center, The Edmond and Lily Safra Children’s Hospital, all from Sheba Medical Center, Ramat Gan, Israel; Ella Lemelbaum Institute of Immuno-Oncology, The Edmond and Lily Safra Children’s Hospital, all from Sheba Medical Center, Ramat Gan, Israel; Division of Hematology and Bone Marrow Transplantation, The Edmond and Lily Safra Children’s Hospital, all from Sheba Medical Center, Ramat Gan, Israel; Division of Pediatric Hematology and Oncology, The Edmond and Lily Safra Children’s Hospital, all from Sheba Medical Center, Ramat Gan, Israel; Gray Faculty of Medical and Health Sciences, Tel Aviv University, Israel; Octane Biotech Inc., Kingston, Ontario K7K 6Z1, Canada; Dina Recanati School of Medicine, Reichman University, Israel

## Abstract

**Background:** Point-of-care manufacturing of autologous CAR T therapy using automated bioreactor systems is an emerging solution to the challenges of high cost and limited access to commercial CAR T therapies. However, the complexity of manual manufacturing methods and the lack of comparability data between established manual processes and automated bioreactors remain key barriers to wider adoption of point-of-care manufacturing. To address these challenges, a manual manufacturing method for CAR T production was adapted to a scalable automated bioreactor and incorporated into clinical trial production.

**Results:** We adapted an existing manual CAR T manufacturing process to the Cocoon^®^ Platform, an automated end-to-end bioreactor, for an established CD19 CAR T product. We enrolled 14 patients with CD19-positive malignancies in an existing phase 2 clinical trial. We manufactured parallel CD19 CAR batches using the new Cocoon-based method and the reference manual method as a backup. Of the 14 enrolled patients for whom we generated products from parallel Cocoon and manual manufacturing, ten were infused with Cocoon-manufactured products, and four were infused with manual-manufactured products. Clinical outcomes for the Cocoon-manufactured products included six complete responses and three partial responses at 28 days after infusion. Two of the patients with partial response achieved a complete response by three months after infusion. The Cocoon-based process required five cleanroom entries and nine hours of hands-on time per product. By comparison, the reference manual process required eight cleanroom entries and 13 hours of hands-on time.

**Conclusions:** The Cocoon Platform automated manufacturing method produced promising CD19 CAR T clinical outcomes compared to a reference manual method with lower hands-on time and a 60% complete response rate at 28 days and 80% complete response by three months.

## Introduction

Most CAR T manufacturing in both commercial and academic settings is performed using open, manual processes. This reliance on highly classified cleanrooms and trained human operators is a major driver of cost [1,2]. Closure and automation of some parts of CAR T manufacturing processes has been achieved with stand-alone equipment and tubing sets. However, many automation solutions address only part of the manufacturing process [3]. Point-of-care manufacturing models involving automated systems such as the Miltenyi CliniMACS Prodigy have shown promise for improving access to CAR T therapies around the world [4–6]. However, on its own, point-of-care manufacturing may not drive down cost per dose to levels below an efficient centralized manufacturing plant [7].

An additional barrier to adoption of point-of-care, automated manufacturing platforms is the uncertainty over comparability between a reference manual process and a new automated process. Indeed, manufacturing method changes can impact product characteristics and toxicity, even if clinical outcomes are the same, as evidenced by a recent report on a manufacturing change for CD22 CAR T from a bag culture method to a Prodigy-based method [8]. Another recent report compared manufacturing outcomes between a Prodigy-based and a Sefia-based CAR T process [9] and demonstrated comparable phenotype and in-vitro potency between these two approaches.

In this study, we adapted an existing CD19 CAR T manufacturing process for use with the Octane Cocoon^®^ Platform. While making this change, we also integrated other process improvements within the same scope of work. This was done to improve aspects such as cost, reproducibility and safety. We performed split-apheresis manufacturing runs with both the reference manual process and the Cocoon-based process. While we show differences in transduction efficiency, CAR T phenotype, and *in vitro* killing activity between the manual- and Cocoon-manufactured products, the Cocoon-manufactured product met the pre-specified release criteria. The 10 patients treated demonstrated acceptable toxicity and favorable clinical responses.

## Results

### Process development and qualification

We compared an established manual manufacturing process for autologous CD19 CAR T that uses a G-Rex100 with an automated process on the Cocoon Platform. Patients were enrolled in an existing phase 2 trial of CD19 CAR T at Sheba Medical Center (NCT02772198) [10]. Patient apheresis product was collected and density gradient centrifugation was performed to obtain peripheral blood mononuclear cells (PBMC). These PBMC were then split and used for parallel, contemporaneous batches using both G-Rex100-based and Cocoon-based processes.

The manual CD19 CAR T manufacturing process has been previously described [10]. In brief, PBMC are isolated via density gradient centrifugation. The cells were stimulated in a flask with soluble OKT-3 antibody and then transduced with a gammaretroviral vector by spinoculation on a RetroNectin-coated plate. After transduction, the cells were transferred to a G-Rex100, expanded, and formulated for fresh infusion on day 10 (Figure 1A, left panel).

**Figure 1.**
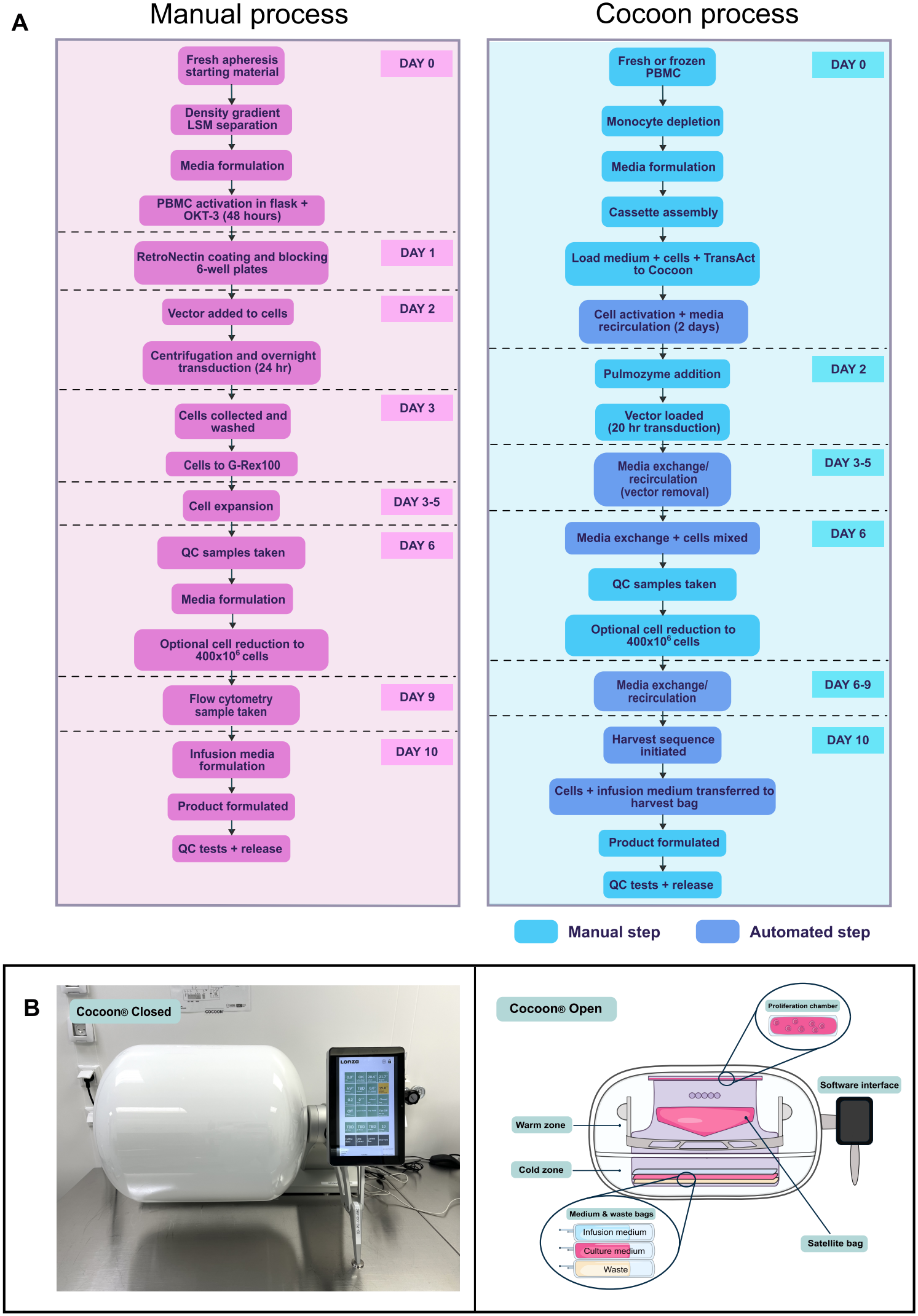
Process diagrams. A, diagram of reference manual process and Cocoon-based process. B, left, photograph of the Cocoon system in a closed door configuration with software interface and status panel on the right side. B, right, diagram of the Cocoon system in an open door configuration with cassette mounted.

We made several changes to adapt this manual process to the Cocoon Magnetic Separation (MagSep) cassette (Figure 1A, right panel), with changes driven by scalability, platform compatibility, and product quality considerations. First, PBMC were depleted of monocytes via short-term three-hour culture in a plastic flask. In the Cocoon process, we optimized the activation, transduction, and expansion. Residual monocytes can promote cell death and inhibition of T cell expansion in high-monocyte starting materials [11]. The reference manual process used a different vessel for each of those steps, which limited monocyte interference. The depletion was made feasible by the switch from OKT-3 to TransAct for activation, as TransAct delivers CD3/CD28 costimulation directly and does not depend on monocytes for costimulatory signals. The monocyte-depleted PBMC were loaded into the Cocoon cassette and activated with TransAct for two days. DNase (Pulmozyme) was added to the culture on day 2 prior to transduction to reduce the risk of DNA aggregates clogging cassette filters and impacting fluid transfer.

Transduction was performed with a soluble cationic peptide (Vectofusin-1) as an enhancing reagent. Utilizing Vectofusin-1 eliminated the complexity of manual handling involving RetroNectin-coated plates and spinoculation. The cells were cultured in the Cocoon through day 10 and formulated for fresh infusion. The Cocoon process incorporated a serum-free medium, in contrast to the manual process which used a human serum-containing medium. Removal of serum eliminates significant process complexity, risk, and labor such as testing, validation of serum products, and supply chain dependency.

The Cocoon automated protocol included specific timing for volume of media exchanges and medium recirculation. The medium recirculation is used to facilitate a homogeneous distribution of nutrients and gases. Process development runs were performed to optimize these parameters and to meet the product release specifications (Supplemental Table 6). Cell proliferation was monitored in real-time using pH sensor data collected from within the proliferation chamber. Our initial protocol had media additions on days 2, 4, and 5 followed by a 50% media exchange on days 6 and 7. Under this protocol, the pH of the culture dropped below 7.0 by day 10 (Figure 2A). To reduce the risk of potential exhaustion of the culture media we added an additional 50% media exchange on day 8 and CO2-based pH biofeedback. The pH and dissolved oxygen (DO) sensor readings were used to set conditional endpoints for medium recirculation steps.

**Figure 2.**
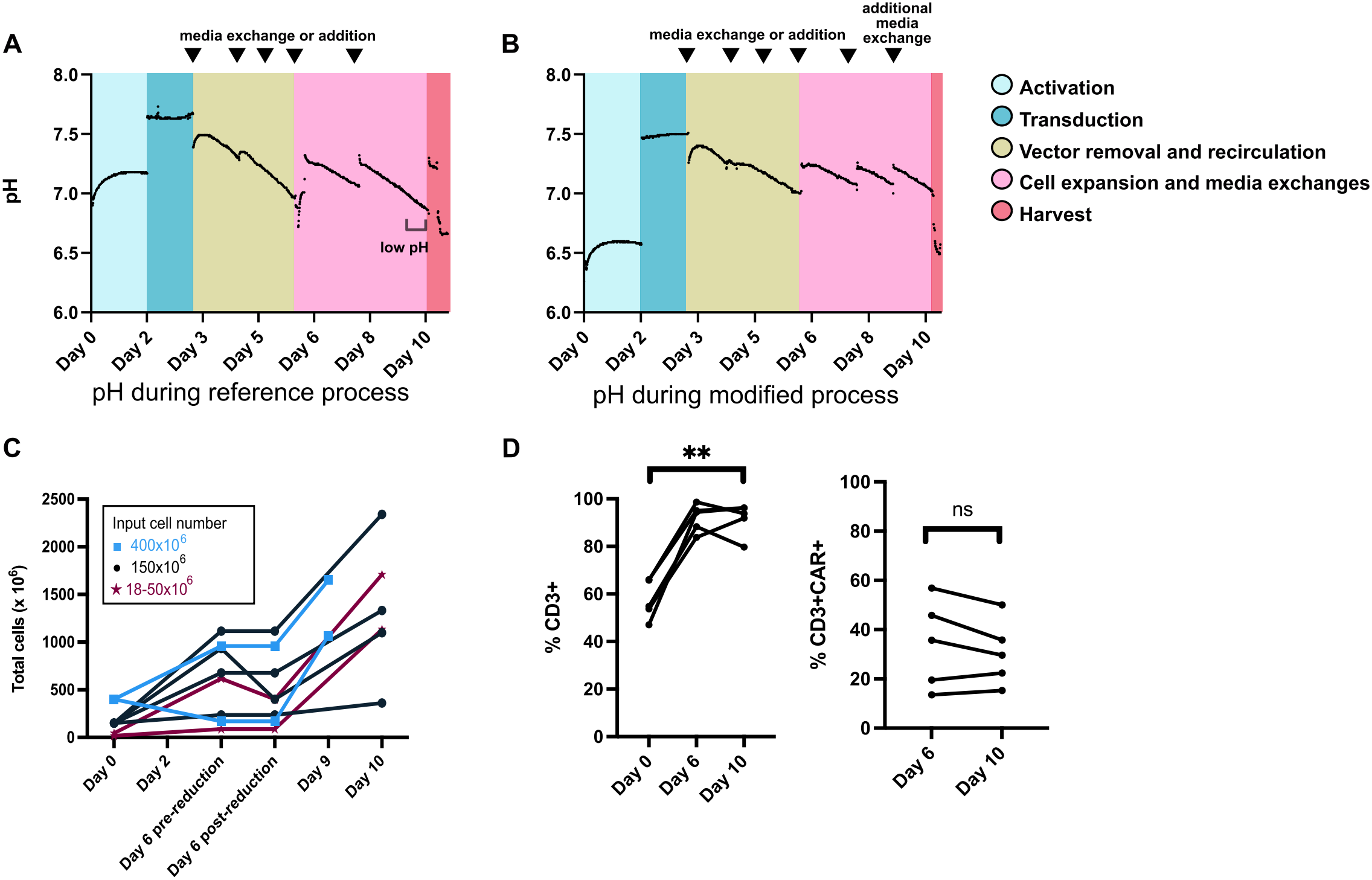
Development of Cocoon-based manufacturing process. A, pH of culture medium in the Cocoon during the full 10-day manufacturing process. B, pH of culture medium in the Cocoon after modifications to the process to include an additional media exchange, and add CO2 based biofeedback control. Triangles mark vector washout (day 3), medium additions (days 4, 5), and 50% media exchanges (days 6, 7, and 8). C. Total cells in the Cocoon proliferation chamber at the indicated time points. Cell number seeded on day 0 is indicated in the legend. D, left, percentage of cells expressing CD3 was measured by flow cytometry in starting material (D0) and in the final product (D10) in qualification run products, n=5. P=0.001 by paired t test. D, right, percentage of cells expressing CD3 and the CAR was measured at day 6 and day 10 in culture. No significant difference was observed (paired t test, p=0.22).

Together these changes resulted in a higher pH, closer to physiological levels, at the end of the culture period (Figure 2B). These software features allow the process to accommodate donor-to-donor variability by responding to real-time culture conditions rather than fixed, time-based parameters.

We also optimized the number of cells seeded into the Cocoon on day 0. We found that a wide range of initial cell numbers (between 18-400×10^6^ cells on day 0) led to robust expansion in most of the qualification runs. We chose to start with 50×10^6^ cells for further manufacturing runs (Figure 2C). We also implemented a reduction in the number of cells in the proliferation chamber to a maximum of 400×10^6^ total cells on day 6. This reduction step was introduced to prevent overgrowth of the culture in the Cocoon. The maximum capacity of the Cocoon MagSep cassette proliferation chamber is 3-4×10^9^ cells. Cell reduction suggests that the length of the process could be shortened in future optimization work, providing an opportunity for cost reduction.

After completion of process optimization, we performed five process qualification runs. In all process qualification runs, we observed the percentage of CD3+ T cells was ≥ 80% by day 10 (range 80-96%, n=5, p=0.001, paired t-test). We observed patient-to-patient variability in transduction efficiency at day 6 and day 10. The range was 15.3-50.0% CD3+CAR+ on day 10 among all five qualification runs. We observed overall stable expression of CAR between day 6 and 10 (Figure 2D).

We amended an existing CD19 CAR T clinical trial to include Cocoon-based manufacturing. We performed parallel Cocoon-based CAR T manufacturing alongside the reference manual-based manufacturing protocol from split apheresis products for 14 patients. The Cocoon-based product was preferentially administered and the manual-manufactured product served as a backup.

### Manufacturing outcomes

Of the 14 parallel manufacturing runs for patients enrolled in the clinical trial, the automated Cocoon Platform produced 12 products that met all release criteria (Table 1 and Supplemental Table 1). Cocoon Platform-manufactured CAR T cell products (n=12) demonstrated a median fold expansion of 81-fold (range: 18-164) with a median final yield of 2.0 × 10⁹ cells on day 10 (Figure 3A, 3B). The median transduction efficiency at harvest was 34% (Figure 3C). Manual-manufactured CAR T products from matched patient-derived apheresis material (n=11) exhibited a median fold expansion of 55-fold (range: 22–120), with a median yield of 1.7 × 10⁹ cells on day 10. The median transduction efficiency was 71% on day 9. One manual run was aborted on harvest day due to laboratory staffing limitations, which reduced the number of runs with full data for both Cocoon and manual processes to 11.

**Figure 3.**
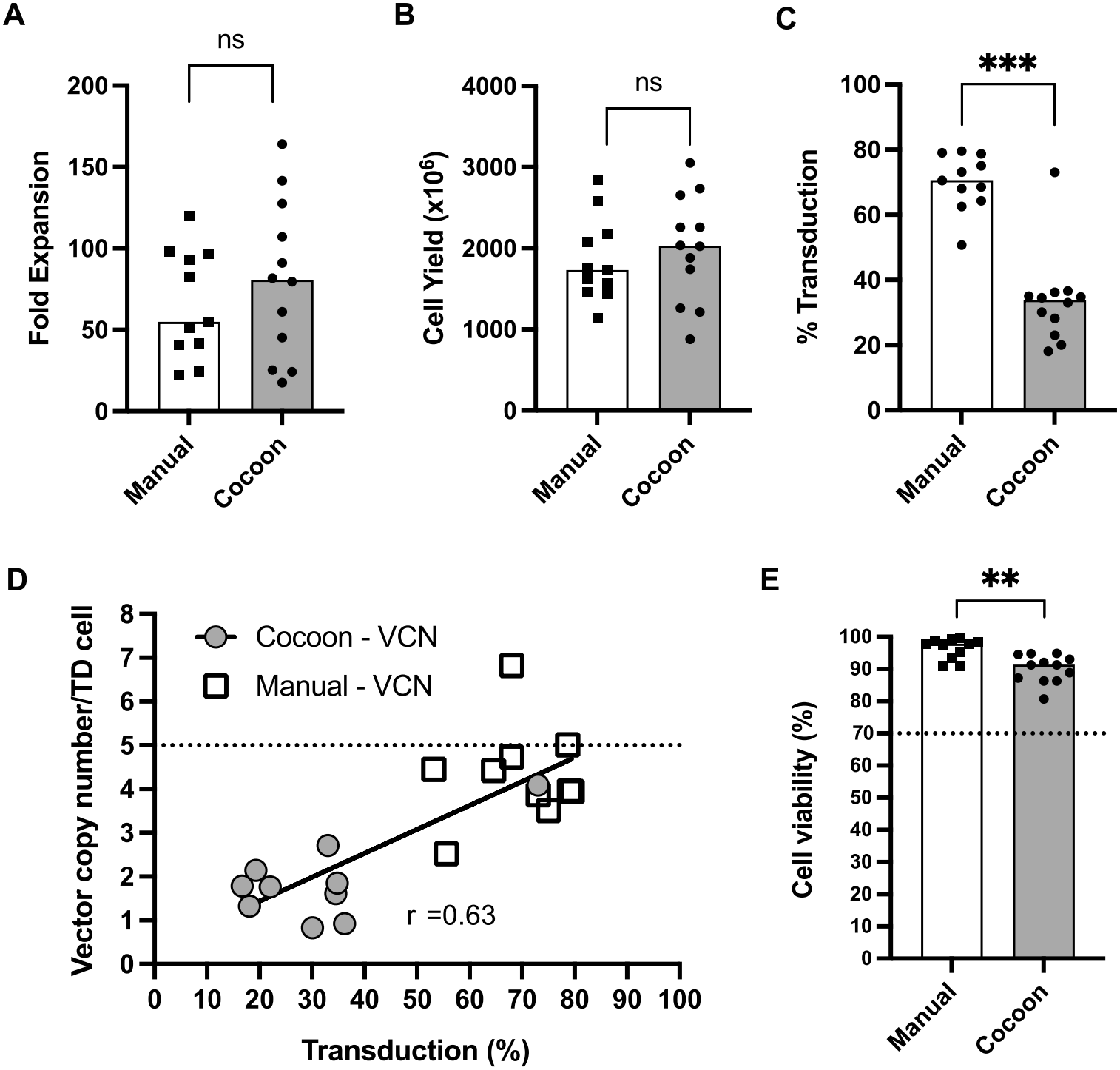
Comparison of results from parallel manual and Cocoon processes. A, Fold expansion, B, total cell yield day 10, and C, percent CAR transduction of CAR T products manufactured using either the reference manual method or Cocoon. No statistical difference was detected for fold expansion or cell yield. The transduction was highly statistically different, n=11 matched pairs. p=0.001 by Wilcoxon matched-pairs signed-rank test. D, vector copy number of the Cocoon and manual products measured by PCR correlates with percent transduction of CAR. Best fit line is for all products. Paired manual products are included for reference. E, cell viability was higher at end of process in the manual method, n=11 matched pairs. p=0.001 by Wilcoxon matched-pairs signed-rank test.

**Table 1.** Comparison of CAR T products manufactured in parallel from split apheresis products using the Cocoon Platform and a reference manual method. P values calculated with Wilcoxon matched-pairs signed rank test.

|  | **Cocoon<br>(n=12)** | **Manual<br>(n=11)** | **P value** |
|---|---|---|---|
| Fold expansion, median | 81<br>(range 18-164) | 55<br>(range 22-120) | ns |
| Transduction efficiency, median | 34%<br>(range 18-73%) | 71%<br>(range 51-80%) | P =0.001 |
| Cell viability, median | 91.3%<br>(range 81-95%) | 97.8%<br>(range 91-100%) | P = 0.001 |
| Total viable cell yield, median | 2.0x10<sup>9</sup> cells<br>(range 0.88-3.1x10<sup>9</sup>) | 1.7x10<sup>9</sup> cells<br>(range 1.1-2.8x10<sup>9</sup>) | ns |

Over the 10-day process, the Cocoon Platform process reduced cleanroom entries and time spent in the cleanroom by approximately 33%. Five entries into the cleanroom were required for the Cocoon process, while 8 entries were necessary for the manual method. Total hands-on time in the cleanroom for the Cocoon process was estimated by operators as 9 hours. In the manual process, operators estimated 13 hours of hands-on time in the cleanroom (Table 2).

**Table 2.** Hands-on time in cleanroom for manufacturing activities.

|  | Cleanroom hands-on time (est. hours) | Cleanroom entries |
|---|---|---|
| Cocoon process | 9 | 5 |
| Manual process | 13 | 8 |

Among the 14 clinical Cocoon runs, there were five formal manufacturing deviations recorded all of which were related directly to the Cocoon or its operator. There were two unexpected mid-process software restarts, two operator-related cases of samples that were diluted during inappropriate draw from a buffer-containing line (written as a single deviation), and one potentially insufficient washout of culture medium during the Cocoon harvest sequence. One of the inappropriately diluted samples resulted in a 3x higher than intended dose infused to a patient. The fifth deviation was a cassette leak that led to process discontinuation. A second process discontinuation was due to a clinical decline of the patient during manufacturing.

Among the 12 Cocoon products released, one was not infused due to clinician preference, and the other was not infused due to a transient software fault during Cocoon processing. The software protocol was successfully restarted, but this event prompted infusion of the parallel manual product based on clinician concern for potential product impact.

There was no statistical difference in fold expansion or total cell yield between products manufactured using the Cocoon Platform and the manual process (Figure 3A, B). Both methods consistently yielded sufficient CAR T cells to meet the target dose. There was a significant difference observed in transduction efficiency between the two groups (Figure 3C), with the manual process yielding higher average transduction. This observation is most likely due to the different transduction methods (spinoculation on a RetroNectin-coated surface versus static transduction with Vectofusin-1). All Cocoon Platform products met the required specification of ≥15% CAR+ cells on day 10. The Cocoon products showed lower average number of vector integrations per transduced cell (vector copy number, VCN) compared to the manual products (Figure 3D).

Cell viability met pre-specified release criteria (>70%) for all products (Figure 3E). We note a lower viability in the Cocoon product, likely due to the use of serum-free medium. A summary of all released Cocoon Platform manufacturing runs is shown in Supplemental Table 1.

Further characterization of the CAR T products showed that the percentage of IFNγ-producing cells in the manual-manufactured products was higher than in the Cocoon-manufactured CAR T products even when corrected for transduction efficiency (Figure 4A, B, C).

**Figure 4.**
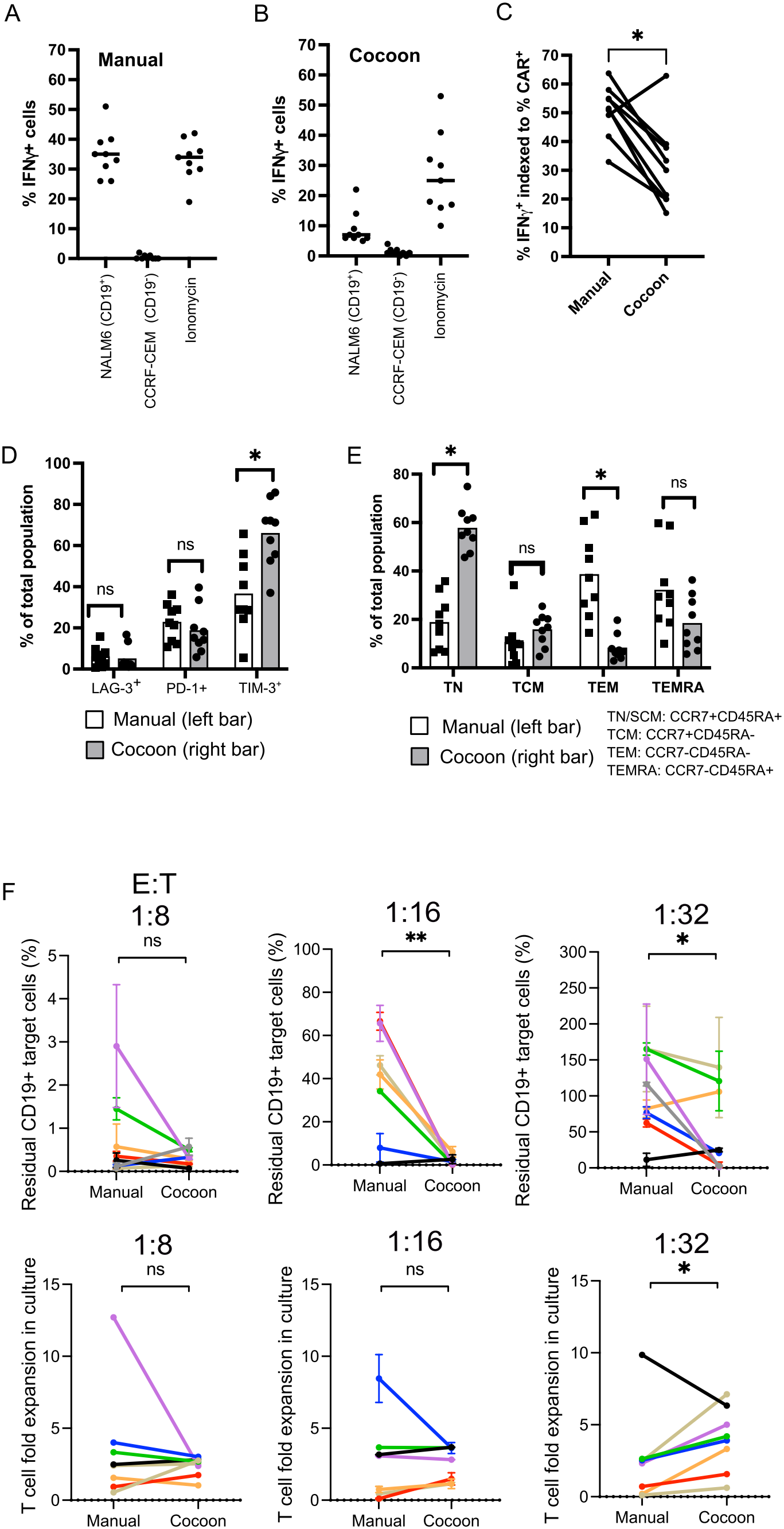
Functional and phenotypic comparison of CAR T with different manufacturing processes. Percentage of CAR T cells with IFN-gamma production in manual-manufactured (A) or Cocoon-manufactured (B) CD19 CAR T cells after co-culture with CD19+ NALM6 cells, CD19 negative CCRF-CEM cells, or treatment with ionomycin (positive control). C, Percentage of cells expressing IFN-gamma was normalized to the percentage of CAR-positive cells. * indicates p<0.05, Wilcoxon matched-pairs signed rank test. D, expression of exhaustion markers by flow cytometry was compared between manual- and Cocoon-manufactured CAR T products. * indicates p < 0.05 by paired t-test. E, comparison of T cell subsets in manual- and Cocoon-manufactured CAR T cells by CCR7/CD45RA staining by flow cytometry. * indicates p < 0.05 by paired t-test. F top row, CAR T cells were incubated with CD19+ NALM6 target cells at the indicated effector-to-target ratios. After 7 days of co-culture, the percentage of target cells remaining compared to a no-T cell culture was measured by flow cytometry. Each line represents matched products. * indicates p < 0.05 by the Wilcoxon matched-pair signed rank test. F bottom row, expansion of CAR T cells in culture with NALM6 cells at the indicated effector to target (E:T) ratios. * indicates p < 0.05 by the Wilcoxon matched-pair signed rank test.

Phenotypic characterization showed differences between the Cocoon- and manually manufactured CAR T products. TIM-3 expression was higher in the Cocoon products compared to the manual products, whereas LAG-3 and PD-1 expression were comparable between the two methods (Figure 4D). We speculate that the observed phenotype reflects an activated cell population and not an exhausted phenotype. The Cocoon products contained more T_NAIVE/SCM_ cells (CCR7^+^CD45RA^+^) and fewer T effector memory (T_EM_, CCR7^-^CD45RA^-^) compared to the paired manual-manufactured products (Figure 4E). Maintaining a higher proportion of less differentiated T cells, such as T_NAIVE_ and TSCM, has been shown to correlate with robust function and greater persistence in CAR-T cell products, and is thus considered a more favorable phenotype [12,13].

To evaluate cytotoxicity in low effector:target (E:T) ratios, CAR T products were co-cultured with NALM6 target cells for 7 days, as previously described [14]. At very low E:T ratios (1:16 and 1:32) the Cocoon products showed more effective target killing (Figure 4F, top panels), which could indicate improved functional potency. Fold expansion in culture of the CAR T cells was comparable between the Cocoon and manual products at lower E:T ratios, with a slightly increased expansion of Cocoon products at an E:T ratio of 1:32 (Figure 4F, bottom panels).

### Clinical outcomes

The 10 patients infused with Cocoon products had a wide range of B cell malignancies including seven with lymphomas and three with B lymphoblastic leukemia.

Clinical outcomes for 10 patients infused with Cocoon products were promising, with an overall response rate of 90%. Six of 10 patients achieved a complete response at 28 days, with ongoing follow-up up to 18 months (Figure 5). Two patients with an initial partial response at 28 days achieved a complete response by three months after infusion, one of whom received an allogeneic hematopoietic stem cell transplant following CAR T infusion. Two patients had progressive disease and died within the follow up period. Immune-related toxicities were overall mild. Cytokine release syndrome (CRS) was reported in six patients (all grade 1-2) and immune-effector cell associated neurotoxicity (ICANS) in six patients, with only one Grade 3 ICANS. No grade 4 or 5 toxicities were reported (Table 3). A full summary of patient characteristics, clinical outcomes, and observed toxicities is listed in Supplemental Table 2.

**Figure 5.**
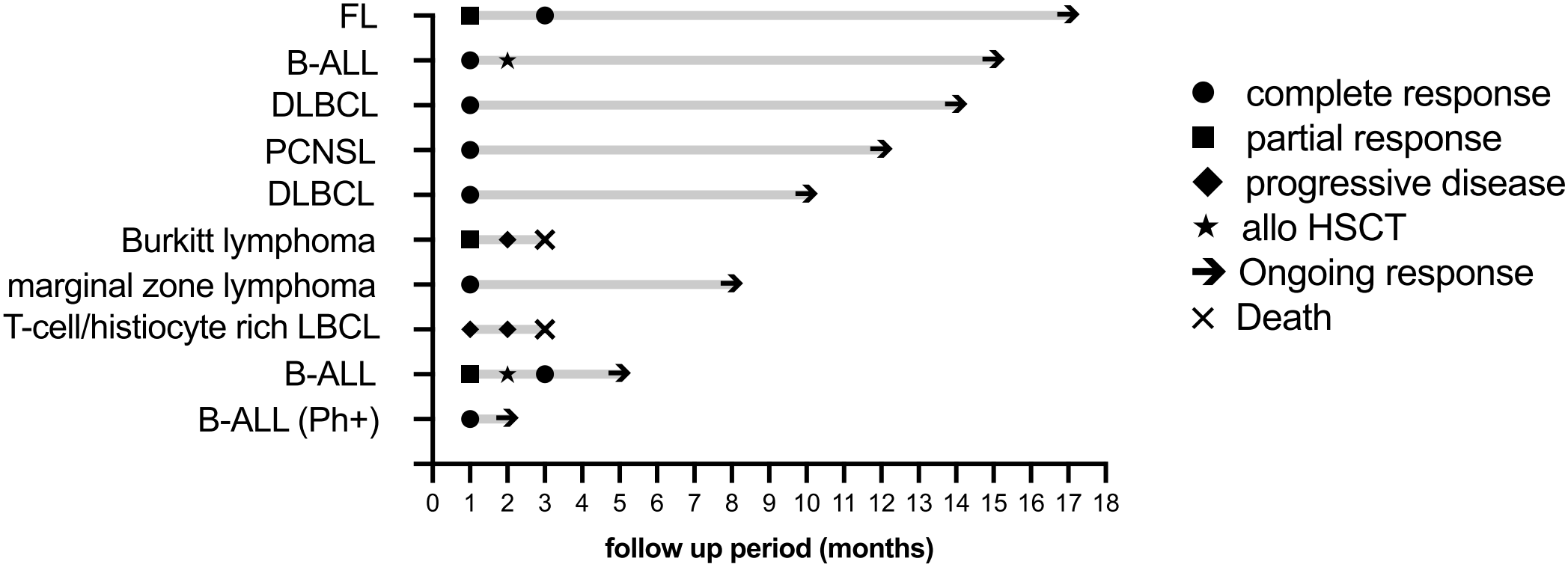
Clinical outcomes of the 10 patients treated with Cocoon-manufactured CD19 CAR T. Patients were infused and followed for response, which was evaluated at 28 days post-infusion. Legend indicates selected clinical events.

**Table 3.** Toxicities among the 10 patients infused with Cocoon-manufactured products.

|  | **Grade 1-2** | **Grade 3** |
|---|---|---|
| **ICANS** | 5/10 | 1/10 |
| **CRS** | 6/10 | 0/10 |

## Discussion

Autologous cell therapy manufacturing is difficult to scale out because every patient is a separate batch. Enabling point-of-care manufacturing of CAR T cell therapies within academic centers has made it possible to drive down cost and vein-to-vein time [5,15]. Closed, automated, approaches to autologous cell therapy manufacturing can potentially decrease both cleanroom and labor costs. Most cell therapy instruments perform only one piece of the manufacturing process and are limited to a few capabilities, such as cell concentration, or culture incubation. Such instruments are thus unable to support most of a full end-to-end manufacturing process. However, several automated platforms are in various stages of development or clinical adoption with the goal of integrating the full range of unit operations required for a complete end-to-end process [3]. Automation through a platform that can integrate multiple unit operations can streamline the manufacturing process, increase reproducibility and traceability, improve process consistency, and reduce operator-induced variability and error. The Miltenyi CliniMACS Prodigy was first to market [16] but other systems have been developed such as the Multiply Labs robotic cluster [17] or the Limula LimONE platform [18]. Here we demonstrate the adoption of the Octane Cocoon Platform for CD19 CAR T manufacturing. We note that the process we describe is not truly end-to-end. We utilized manual density gradient separation of PBMC and monocyte depletion at the beginning of the process. We also utilized manual formulation, fill, and finish at the end of the process. Manufacturing on the Cocoon Platform reduced operator cleanroom entries and hands-on time, resulting in lower labor requirements and operational risks. Future process improvement could include leveraging the Cocoon’s capability for T cell selection as an alternative to density gradient centrifugation followed by monocyte depletion via plastic adsorption. Additional optimization, including shortening the process duration and incorporating in-process calculations for final formulation into the Cocoon workflow, could further streamline manufacturing and reduce manual handling.

There were important differences between the reference manual CAR T manufacturing process and the Cocoon process in this report. A static transduction using a cationic peptide transduction enhancer was performed on the Cocoon Platform, enabling a simpler workflow compared with the additional steps required for RetroNectin and spinoculation-based transduction in the manual process. Transduction efficiencies were lower with static transduction but were still within the required range for product release, and were associated with lower VCN. Reducing transgene integrations is beneficial for ensuring consistency in meeting the VCN specification of <5 copies per transduced cell, while also potentially contributing to a safer product. Another process change was the use of serum-free medium (4Cell Nutri-T GMP) in the Cocoon process, rather than a serum-containing medium (AIM-V + human AB serum) as used in the manual process. Serum-free media provides a simplified and adequate alternative to serum-based media and reduces regulatory and quality burden associated with human serum lot variability [19]. We observed slightly lower end-of-process viability of the cells grown in serum-free medium, which did not appear to impact fold expansion or functional potential of the CAR-T product. Despite having a lower transduction efficacy and lower IFN-gamma production per transduced cell, the Cocoon-products showed superior functional performance in prolonged co-cultures with tumor targets at very low E:T ratio. This may be related to the Cocoon-product phenotype, characterized by higher naive and stem central memory T cells, in comparison to the manually manufactured CAR T cells. Also, the stimulation using TransAct (which activates cells through CD3/CD28) instead of OKT3 may lead to different product phenotypes [20,21].

After completing process development and manufacturing qualification, we obtained national regulatory and ethics committee approval for use of the Cocoon for manufacturing of CAR T products in an ongoing phase 2 clinical trial. We enrolled and infused patients with the Cocoon-manufactured product. The overall response rate (90%) and complete response rate (60%) are in line with current CAR T cell data, and with our experience with manually manufactured cells [15]. In reviewing historic results from our center, manually manufactured cohorts resulted in CR rates were 90% in B-ALL (n=20) [22], 85% in follicular lymphoma at day 28 (88% ORR; n=26) [23], and 42% in LBCL at day 100 (n=94) [15].

FDA released a draft guidance in 2023 on comparability studies required with manufacturing changes for cell and gene therapies [24]. Regulatory guidance scales comparability evidence to development stage [24–26], and in early-phase studies the primary concern is avoiding adverse impact on safety. Platform and ancillary-material changes that do not alter the CAR construct, vector, or cellular source are managed through a protocol amendment supported by risk-based analytical comparability rather than requiring a new clinical trial. The study design described here is broadly consistent with the FDA recommendations for assessment of manufacturing changes to cell and gene therapy products with variable starting material. Our approach implemented the elements recommended for autologous products: split-source, contemporaneous manufacturing from patient apheresis at clinical scale, paired analysis, characterization beyond release testing including functional assays, and a parallel manual backup as an additional safeguard. Despite the variability in patient material, the Cocoon products met all the same release criteria as the manual products. The Cocoon products delivered the same CAR dose with lower VCN and showed acceptable safety and promising clinical responses.

Taken together, these results provide a practical proof-of-concept for transitioning an ongoing CAR T cell therapy trial from manual to an automated manufacturing process in a point-of-care setup. Automation may help address key barriers to the broader implementation of ex vivo cell therapies by reducing manufacturing complexity and costs, improving process standardization and scalability, enabling decentralized point-of-care manufacturing and expanding access to these therapies.

## Materials and Methods

### Manual CAR T manufacturing process

The manual CAR T manufacturing process using a G-Rex100 bioreactor (P/N 80500, Wilson Wolf) as the primary culture vessel was performed as previously described[10].

### Automated CAR T manufacturing process

The automated CAR T manufacturing process was performed using the Cocoon^®^ Platform (Cat#100-002-001-000, Octane Biotech Inc) and the Cocoon^®^ Magnetic Separation (MagSep) Cassette (Cat# 290-460-101-00M, Octane Biotech Inc).

### Cocoon protocol

A custom electronic protocol was developed for the Cocoon Platform. The protocol is designed to perform all necessary steps for transduction, cell maintenance, expansion, in-process sampling, and formulation. These steps include automatic media exchanges, tilting and rocking to mix cells, peristaltic pump control, and media recirculation. A summary of the protocol is presented in Supplemental Table 3.

Expansion medium and infusion medium were loaded to the Cocoon cassette reservoir, where they are stored throughout the process at 2-8° C refrigeration temperature. The upper portion of the Cocoon cassette is maintained at the setpoint of 37°C. Dissolved oxygen and pH readings were programmed every 10 minutes during active recirculation. CO2-based pH biofeedback and recirculation were incorporated into recirculation steps to control pH Critical parameters such as warm and cold zone temperatures, CO2 concentration, and seal pressure were monitored throughout the ten-day process via the Cocoon tablet or remote access. An electronic batch report was available at the end of the process that documented all steps performed, critical parameters, and deviations from the protocol.

### PBMC separation and monocyte depletion

Peripheral blood mononuclear cells were produced from apheresis product using Lymphoprep via density gradient centrifugation. PBMCs were evaluated for viability, cell number, and percentage of CD3+, CD19+, and CD14+ cells. Monocyte depletion from PBMC starting material was performed in a plastic culture flask (T175). In brief, the cells are placed in 4Cell Nutri-T GMP culture medium (Sartorius) in the flask for 3 hours, which results in monocytes sticking to the plastic.

### Seeding and Cocoon activation

After the monocyte depletion, cells were collected via gentle pipetting, centrifuged, and resuspended in 4Cell Nutri-T with 360 IU/mL IL-2 (Proleukin, Iovance Biotherapeutics) and TransAct (Miltenyi) at the recommended volume per cell concentration (1:52.5). The cells were transferred to a loading bag and transferred to the Cocoon. PBMCs were seeded with TransAct into the proliferation chamber on day 0 and left static to settle to the bottom of the chamber for four hours.

Recirculation of medium supplemented with IL-2 through the proliferation chamber, satellite bag, and crossflow reservoir at a rate of 5mL/min occurred until day 2, with media flow maintained above the settled cell layer so as not to disrupt it.

### Cocoon Pulmozyme incubation

As prompted by the Cocoon Protocol, the recirculation was paused by the operator for the pH sensor calibration. Pulmozyme (Hoffmann-La Roche) was added to the satellite bag manually using closed system reagent transfer. Pulmozyme was recirculated into the proliferation chamber for 30 minutes before removal and replacement with fresh media. This recirculation was performed to ensure uniform distribution.

### Cocoon viral vector transduction

The proliferation chamber was drained to 60 mL volume. Retroviral vector expressing the CD19 CAR was pre-incubated with Vectofusin-1 (Miltenyi) and 4Cell Nutri-T GMP (Sartorius) serum-free medium and then transferred to a loading bag. An exterior loading bag was then attached to the Cocoon cassette, and the vector solution was transferred into the proliferation chamber. The Cocoon mixed the cells and vector using tilts and rocking from 30 to -30 degrees. The culture underwent a static transduction process for 20 hours at 37 °C. The viral supernatant was then drained to waste and fresh, pre-warmed, media was added to the chamber via the automated protocol.

### Cocoon cell expansion

The culture expansion process included culture media recirculation and media exchanges for maintenance of the cells. On days 4 and 5, a total of 210 mL of fresh medium with IL-2 was added to the recirculation of 5-10 mL/min until day 6. On day 6, as prompted by the Cocoon the protocol, recirculation was interrupted by the operator to take QC media and cell samples. Afterwards, a 50% media exchange was executed, followed by recirculation at a 12 mL/min rate. Two additional 50% media exchanges were scheduled on day 7 and day 8. Recirculation continued (15-18 mL/min) through day 9 until the operator triggered the harvest sequence remotely on day 10. The total circulating volume was approximately 430 mL from day 5 with media exchanges from day 6-8. Remote monitoring was performed to ensure cell expansion progressed as intended during the process.

### Harvest and formulation

On day 10, cells were automatically washed and re-suspended in infusion medium (Plasma-Lyte 148 [Baxter], human albumin [Zenalb], 360 IU/mL IL-2) by the Cocoon. The harvest product, approximately 110 mL of cells in infusion media, was transferred by the Cocoon to an infusion bag. The volume required for the dose (1×10^6^ CAR+ cells/kg) was calculated using flow cytometry results acquired on day 10. The intended amount of cells for the dose was then transferred aseptically to the final product bag. Infusion media was added to reach a total volume of 110 mL.

### Cell counting and viability

For determination of live cell concentration and viability of PBMCs and T cells the NucleoCounter® NC-202 (ChemoMetec) image-based cell counter, together with Via2-Cassette™ (ChemoMetec) were used.

### Flow cytometry for T cell subsets

Flow cytometry assays for identifying T cell subsets and exhaustion markers were performed on a DxFLEX B5-R3-V5 (Beckman Coulter).

Conjugated antibodies used for these assays are listed in Supplemental Table 4.

### Interferon gamma production assay

CAR T cells were cultured with NALM6 target cells (CD19+) for 4 hours in the presence of GolgiPlug protein transport inhibitor (BD 555029). The cells were harvested, stained with BV510 anti-human CD3 (BD, 344828), fixed, permeabilized, and stained with PE anti-human interferon gamma (BD, 559327).

### Cytotoxicity assay

CAR T cells were plated with targets at three different E:T ratios, with a control condition of target cells only. Co-culture wells were monitored for 7 days and media was replaced every 2-3 days. After a co-culture period of 7 days, the cells were counted and analyzed by flow cytometry to check for cell survival and identity.

### In-process testing during CAR T manufacturing

The in-process testing plan followed during the manufacturing process is summarized in Supplemental Table 5. These tests were used for product information and monitoring, and some tests were used to determine process continuation.

### Anti-CD19 CAR expression Flow Cytometry analysis

Anti-CD19 CAR expression on the T cell product was analyzed on days 6 and 10 by flow cytometry to evaluate the transduction efficiency. Cells were stained with CD19 CAR Detection Reagent (anti-human Biotin REAfinity™ MACS, Miltenyi cat.# 130-115-965 and secondary anti-Biotin APC REAfinity MACS, Miltenyi, cat. # 130-110-952) antibody, and Anti-Human CD3 antibodies (Pacific Blue conjugated CD3, Biolegend, cat. # 344824). FACS analysis was performed at the QC Laboratory within three hours. Samples were measured using a MACSQuant FACS cytometer (Miltenyi Biotec). Samples were analyzed by FlowJo software (FlowJo LLC, Ashland, OR). QC passes, if the cells are double positive (≥10% for day 6 and ≥15% for day 10 as tested by CD19 CAR detection reagent (frequency of transduced T cells) and anti-CD3 (T cell identity).

### Product release testing

On the harvest day, the CD19 CAR T product from the Cocoon was collected and subjected to final release QC testing. The dose calculation for the drug product was performed based on the flow cytometry assay data obtained from the day 10 harvest product. The endotoxin, pH, sterility, and gram stain tests for release were performed on fresh drug products in final formulation. Sterility, mycoplasma, and vector copy number tests for release were performed on day 6 intermediate product.

Replication-competent retrovirus (RCR) testing was not performed under an agreement with the regulator. A complete summary of the product release testing is presented in Supplemental Table 6.

### Vector copy number analysis

Vector copy number per transduced cell was determined by qPCR assay. One primer-probe set targeted the conserved region of the integrated proviral sequence and another primer-probe set targeted an autosomal gene present in 2 copies per diploid genome (TRIT1). The ratio of these two genes was measured with a standard curve, yielding proviral copies per genome. This value was divided by the percent transduction to yield the vector copy number per transduced cell.

### Statistical analyses

All analyses were performed in GraphPad Prism 11. Specific statistical tests used are indicated in the figure legends.

## Data Availability

All data produced in the present study are available upon reasonable request to the authors.

## Ethics statement

The clinical trial was performed according to the Declaration of Helsinki. It was approved by the Israel Ministry of Health (20161748) and by the Sheba Medical Center ethics committee (2076-15-SMC). All clinical trial subjects provided informed consent.

## CRediT authorship contribution statement

**Sarah Danis:** Investigation, Methodology, Writing – review & editing. **Tal Ogen:** Investigation, Methodology. **Danielle Keizer:** Investigation. **Fatima Awwad:** Investigation. **Moria Levy:** Investigation. **Shiri Meron-Sudai:** Investigation, Formal analysis. **Irina Tachlytski:** Investigation, Formal analysis. **Mazal Siman-Tov:** Investigation, Formal analysis. **Amilia Meir:** Investigation, Formal analysis. **Sivan Yakobi:** Project administration. **Orit Itzhaki:** Methodology, Resources, Writing – review & editing. **Abraham Avigdor:** Investigation, Resources, Writing – review & editing.

**Ronit Marcus:** Investigation, Resources, Writing – review & editing. **Elad Jacoby:** Investigation, Resources, Writing – review & editing. **Dror Harats:** Funding acquisition, Resources, Supervision, Writing – review & editing. **Kathleen Zohorsky:** Methodology, Software, Resources, Writing – review & editing. **Ido Nevo:** Methodology, Software, Resources, Writing – review & editing. **Tamara Laskowski:** Methodology, Software, Resources, Writing – review & editing. **Jonathan H. Esensten:** Conceptualization, Funding acquisition, Supervision, Project administration, Visualization, Writing – original draft, Writing – review & editing.

## Declaration of generative AI and AI-assisted technologies in the manuscript preparation process

During the preparation of this work, the authors used Claude for proofreading. The authors reviewed and edited the output as needed and take full responsibility for the content of the published article.

---

**Supplemental Table 1.** Summary of manufacturing outcomes from 12 products manufactured with the Cocoon platform.

| **Run** | **Actual cell yield (x10<sup>6</sup>)** | **Transduction (%)** | **Total CAR+ T cells (x10<sup>6</sup>)** | **Cell viability (%)** | **Patient weight (kg)** | **Dose infused (x10<sup>6</sup> CAR+ T cells/kg)** |
|---|---|---|---|---|---|---|
| 1 | 1881 | 73.0 | 1373 | 87.2 | 40.0 | Not infused, Cocoon software error |
| 2 | 2025 | 36.2 | 733 | 88.9 | 122.0 | 1.0 |
| 3 | 2655 | 34.5 | 916 | 91.3 | 71.0 | Not infused, clinician preference |
| 4 | 2034 | 18.1 | 368 | 92.0 | 92.0 | 1.0 |
| 5 | 2736 | 30.1 | 824 | 93.0 | 100.0 | 3.0 * |
| 6 | 1260 | 33.0 | 416 | 91.3 | 107.0 | 1.0 |
| 7 | 2259 | 34.8 | 786 | 94.8 | 63.0 | 1.0 |
| 8 | 878 | 28.2 | 248 | 80.7 | 43.0 | 1.0 |
| 9 | 1215 | 20.0 | 243 | 86.3 | 57.0 | 1.0 |
| 10 | 3051 | 23.0 | 702 | 86.3 | 44.0 | 1.0 |
| 11 | 2259 | 35.0 | 791 | 94.9 | 26.9 | 1.0 |
| 12 | 1740 | 36.6 | 637 | 94.5 | 55.0 | 1.0 |
| **Mean** | **1999** | **33.5** | **670** | **90.1** |  |  |
| **Median** | **2030** | **33.8** | **717** | **91.3** |  |  |

\*3× intended dose infused due to incorrect cell count due to sampling line dilution.

**Supplemental Table 2:** Characteristics and outcomes of patients infused with Cocoon-manufactured CD19 CAR T cells (n = 10). Age ranges are used to avoid including potential identifying information.

| **Pt** | **Age range/Sex** | **Diagnosis** | **Stage / risk** | **Response** | **CRS max. grade** | **ICANS max. grade** |
|---|---|---|---|---|---|---|
| 1 | 46-50/M | FL | Stage 4 | PR → CR<br>(3 mo) | 0 | 0 |
| 2 | 21-25/M | B-ALL (Ph-like) | High risk | CR | 1 | 0 |
| 3 | 61-65/M | DLBCL | Stage 3 | CR | 0 | 0 |
| 4 | 66-70/M | PCNSL | N/A | CR | 1 | 1 |
| 5 | 76-80/M | DLBCL | Stage 4 | CR | 0 | 0 |
| 6 | 21-25/F | Burkitt lymphoma | Stage 4 | PR → PD | 2 | 1 |
| 7 | 61-65/F | Marginal zone lymphoma | Stage 3 | CR | 1 | 2 |
| 8 | 31-25/F | T-cell/histiocyte-rich LBCL | Stage 4 | PD | 0 | 1 |
| 9 | 6-10/F | B-ALL (pediatric) | High risk | PR → CR at 3 mo (after alloHSCT) | 1 | 3 |
| 10 | 26-30/F | B-ALL (Ph+) | High risk | CR (CAR T was allogeneic, from HSC donor) | 1 | 1 |

**Supplemental Table 3.** Summary of major steps in Cocoon manufacturing protocol.

| **Day** | **Process** | **Cocoon circulating volume (mL)** | **Recirculation rate (mL/min)** |
|---|---|---|---|
| 0 | Cell seeding and stimulation | 420 | 5 |
| 1 | Recirculation | 420 | 5 |
| 2 | pH calibration, DNase (Pulmozyme) addition, sample for cell count, media sample, viral vector transduction (20 hours) | 165 | 0 |
| 3 | Viral vector washout | 220 | 5-8 |
| 4 | Medium addition (110 mL) | 330 | 5-10 |
| 5 | Medium addition (100 mL) | 430 | 10 |
| 6 | Sample, 50% media exchange | 430 | 12 |
| 7 | 50% media exchange | 430 | 12-15 |
| 8 | 50% media exchange | 430 | 15 |
| 9 | Recirculation | 430 | 15-18 |
| 10 | Harvest | N/A | N/A |

**Supplemental Table 4:** Antibodies for T cell subset assays.

| **Antibody** | **Catalog number** | **Manufacturer** |
|---|---|---|
| CD45RA-BV570 | 304132 | BioLegend |
| CCR7-PE (CD197) | 353203 | BioLegend |
| TIM-3 (CD366)-BV650 | 345028 | BioLegend |
| LAG-3 (CD223)-Pacific Blue | 369342 | BioLegend |
| PD-1 (CD279)-PE | 379210 | BioLegend |

**Supplemental Table 5:**
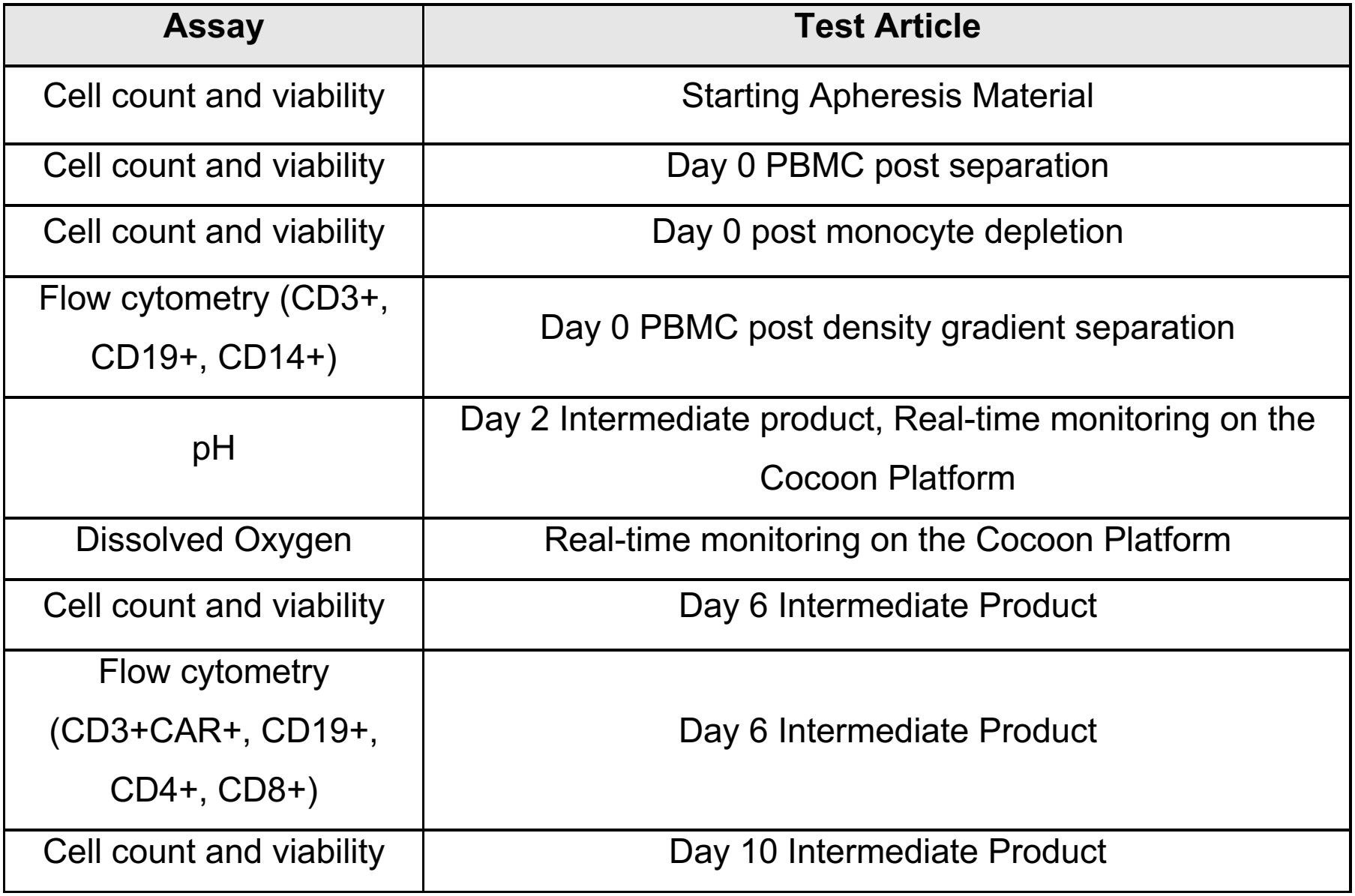
List of in-process testing for Cocoon process.

| **Assay** | **Test Article** |
|---|---|
| Cell count and viability | Starting Apheresis Material |
| Cell count and viability | Day 0 PBMC post separation |
| Cell count and viability | Day 0 post monocyte depletion |
| Flow cytometry (CD3+, CD19+, CD14+) | Day 0 PBMC post density gradient separation |
| pH | Day 2 Intermediate product, Real-time monitoring on the Cocoon Platform |
| Dissolved Oxygen | Real-time monitoring on the Cocoon Platform |
| Cell count and viability | Day 6 Intermediate Product |
| Flow cytometry (CD3+CAR+, CD19+, CD4+, CD8+) | Day 6 Intermediate Product |
| Cell count and viability | Day 10 Intermediate Product |

**Supplemental Table 6:**
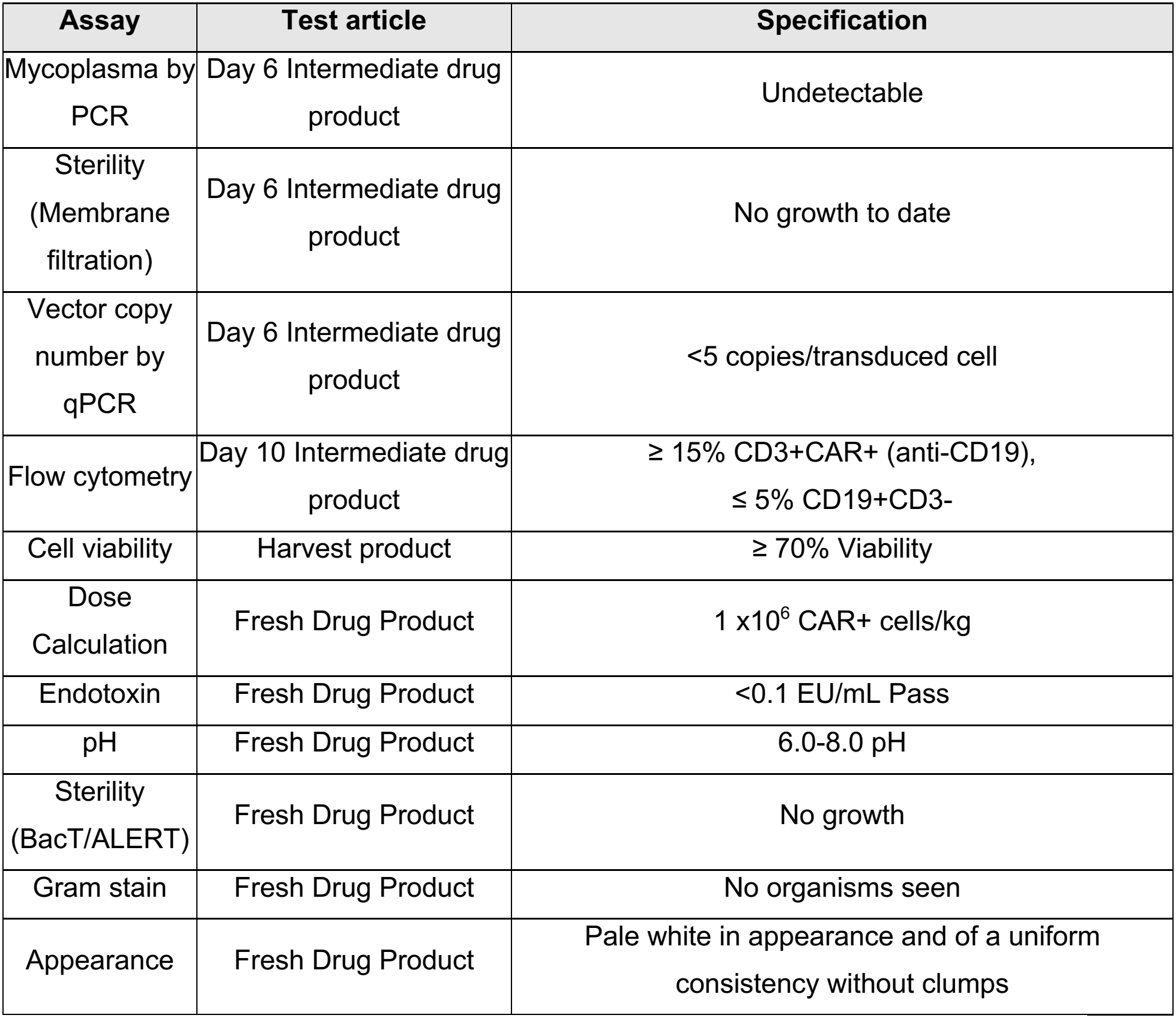
Cocoon Product Release Testing.

| **Assay** | **Test article** | **Specification** |
|---|---|---|
| Mycoplasma by PCR | Day 6 Intermediate drug product | Undetectable |
| Sterility (Membrane filtration) | Day 6 Intermediate drug product | No growth to date |
| Vector copy number by qPCR | Day 6 Intermediate drug product | <5 copies/transduced cell |
| Flow cytometry | Day 10 Intermediate drug product | ≥ 15% CD3+CAR+ (anti-CD19),<br>≤ 5% CD19+CD3- |
| Cell viability | Harvest product | ≥ 70% Viability |
| Dose Calculation | Fresh Drug Product | 1 x10<sup>6</sup> CAR+ cells/kg |
| Endotoxin | Fresh Drug Product | <0.1 EU/mL Pass |
| pH | Fresh Drug Product | 6.0-8.0 pH |
| Sterility (BacT/ALERT) | Fresh Drug Product | No growth |
| Gram stain | Fresh Drug Product | No organisms seen |
| Appearance | Fresh Drug Product | Pale white in appearance and of a uniform consistency without clumps |

